# Factors associated with ongoing genital - urinary incontinence among women repaired at Bugando medical centre in Mwanza, Tanzania

**DOI:** 10.64898/2026.12.01.26369378

**Authors:** Faustine S. Mwita, Elieza Chibwe, Richard Kiritta, Albert Kihunrwa, Edgar Ndaboine

## Abstract

**Objective:** The aim of this study was to determine the treatment outcome and factors associated with ongoing genitourinary incontinence post fistula repair.

**Method:** This was a prospective cohort study involving 120 women with genitourinary fistula from maternity and gynaecological ward at the consultant hospital (Bugando Medical Centre) in a period of 10-month, convenience sampling was used to meet the desired sample size. Structured questionnaire was used to correct patients and fistula characteristics before surgery and 14-21 days post fistula repair to check for treatment outcome using dye test.

**Results:** Hundred and twenty (120) women with genitourinary fistula were enrolled, repaired and followed-up for 14-21 days post repair, majority of the women were from rural area 103(86%) with a median age of 31 years. Caesarean section was found to be the leading mode of delivery 73(60.1%) with majority delivering in health facilities (96%) despite the high rate of still birth of 96(80%). Juxta cervical fistula was found to be dominant fistula characteristic by 50(41.7%), ureteric fistula 19(15.8), and circumferential fistula 10(8.3). Successful treatment outcome was observed to 96(80%) with 24(20%) post repair incontinence, circumferential fistula was found to be associated with post repair incontinence.

**Conclusion and recommendation:** The overall post repair incontinence is still high above the desired by FIGO of 10%, with circumferential (0.04) being one of the factors associated with post repair incontinence. Expert knowledge should be impacted especially in complex fistula repair such as circumferential fistula and other complex fistula as they have been reported to have less success rate when operated by surgeons with basic knowledge in fistula repair.

## INTRODUCTION

Genital-urinary fistula is a complication of childbirth occurring commonly in developing countries, this abnormality results from prolonged obstructed labour which is usually associated with delays in seeking or receiving appropriate emergency obstetric care or as a surgical complications(1). Globally, WHO estimates an incidence of about 50,000-100,000 cases of which 33,000 cases occur in Sub-Saharan Africa and Asia,(4) with 2 million women living with fistula, of which 1.5 million are found in Sub-Saharan Africa and Asia (5)(6).

In East Africa there is no significant variation in the incidence of genital-urinary fistula occurrence, Uganda has an incidence of 1900 cases among women of reproductive age(7). Kenya has an incidence of 3000 cases per year(8), and Tanzania has an incidence of 2500-3000 cases per year(9), a significant variation has been found in Ethiopia with an incidence of 9000 cases annually(11). Despite the physical complications of fistula, studies from Sub-Saharan Africa have highlighted other catastrophic effects of fistula such as social-economic effects, self-isolation due to stigma, depression, among women with fistula (15) and the effects are more pronounced to those who stay with un-repaired fistula or those with residual fistula post repair.

Regarding the catastrophic effects of fistula the WHO emphasize on success rate for first fistula repair closure to be 85%, of which 90% should be without incontinence, with an accepted 10% failure of fistula closure (21). Data from the fistula foundation logbook at Bugando Medical Centre Showed 278 women with fistula were operated at BMC, of which 216(78%) women were dry, 62(22%) women had ongoing incontinence post fistula repair but unfortunately the factors associated with the ongoing incontinence post repair are not known and have not been studied. The desired success rate by WHO have been found to be affected by different factors such as fistula size, site of the fistula, degree of scarring, previous repair attempt, labour duration, combined fistula, circumferential fistula, surgeon ability to repair, and urethral length of less than 3.5 centimetres to affect the treatment outcome at different percentages(36,37).

Surgeon classification and fistula complexity as recommended by FIGO has shown some evidence to affect the treatment outcome of genitourinary fistula in some parts of Africa, a recent study from a fistula centre in Nigeria in 2018 reported improved outcomes for complex fistula operated by surgeons with expert levels in fistula repair by 86% as compared to 64% by surgeons with basic level in fistula repair(47),

## MATERIAL AND METHOD

This was a prospective cohort study involving 120 women with genitourinary fistula from maternity and gynaecological ward at the consultant hospital (Bugando Medical Centre) in a period of 10-month, convenience sampling was used to meet the desired sample size, with an exclusion of women with cancer related fistulas and those with reduced bladder capacity that is beyond repair. Consent and assents were sought from patients before enrolment in a study, file numbers were used instead of patient names to maintain confidentiality.

Structured questionnaire were used to collect both patient and fistula characteristics before and after fistula repair, general maternal health was obtained by calculating the body mass index (kg/m^2^) and Judith Goh’s classification was used to classify fistula size, scarring, and urethral length, urethral length was measured using a foley catheter which was ballooned then retracted at the level of the external urethral meatus then marked, then un-ballooned, then taken out for re-ballooning to measure the distance from the proximal of the balloon to the external urethral meatus mark to get a urethral length. Fistula size were estimated intraoperative after the patient has been given anaesthesia, post repair patient stayed with urethral catheter for 14-21 days where dye test was done to asses for ongoing incontinence, collected data were recorded in excel sheet then uploaded to STATA version 13 for analysis, where by a p-value of 0.05 or less was considered statistical significance.

## RESULTS

### Socio-demographic characteristics of women with genitourinary fistula repaired at Bugando Medical Centre

During the study period, a total of 120 patients were recruited from gynecological and maternity wards at Bugando Medical Centre. The majority of the women were found to reside in rural areas 103(86%) with the median age of 31 (IQR 29.5-33) years, with half of them reported to have acquired a formal education 71(59%), and 97(80%) of them being peasants. (**See table 1 below**)

**Table 1:**
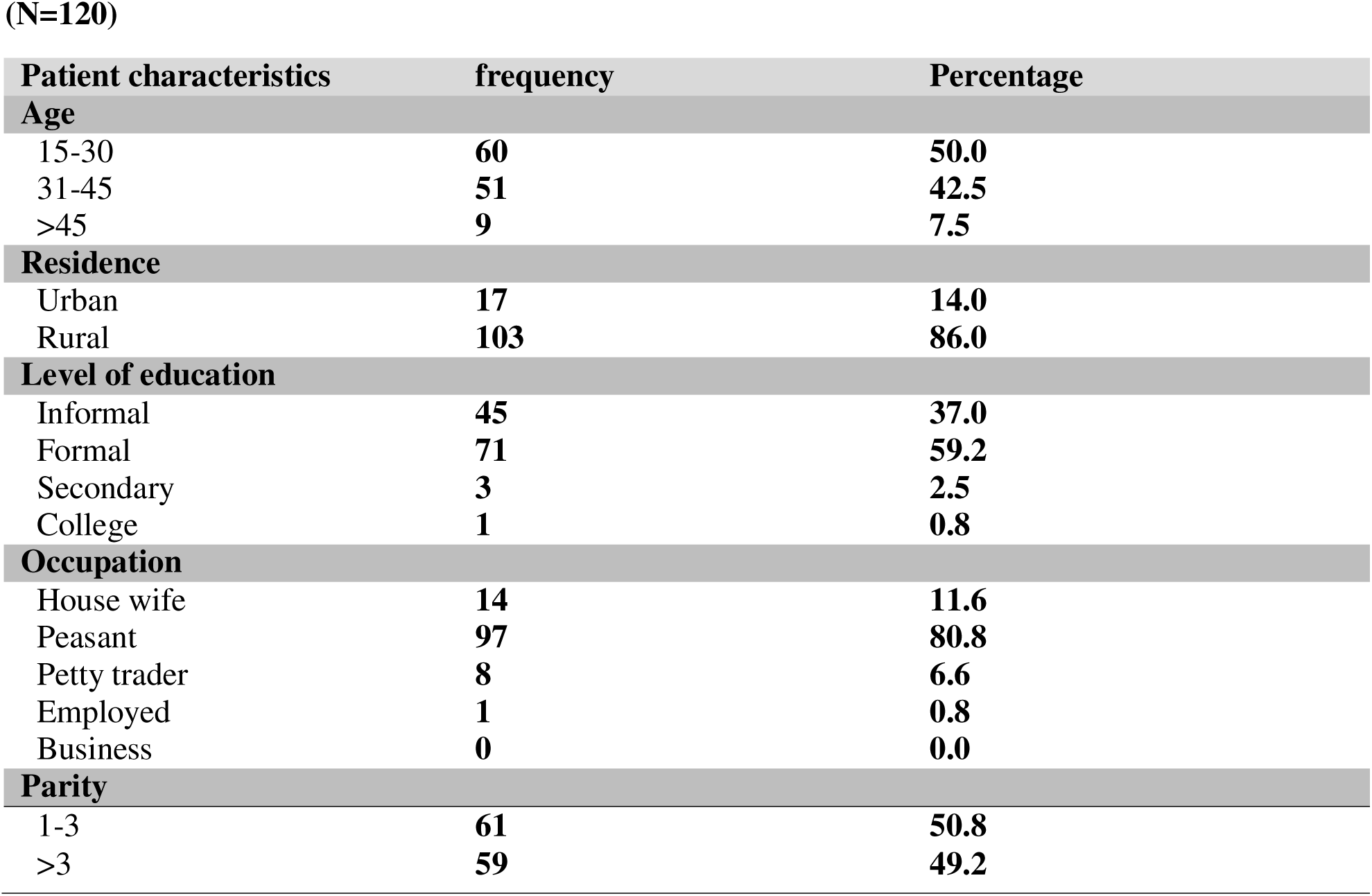
Socio-demographic characteristics of women with genitourinary fistula repaired at Bugando Medical Centre.

### Maternal and fetal characteristics of women with genitourinary fistula repaired at Bugando Medical Centre

In this study, the commonest event that preceded fistula occurrence was operative delivery mainly caesarian section 73 (60.1%) followed by vaginal delivery 32(26.7%) and lastly was caesarian hysterectomies following obstetric complications 13(12.5%). The majority of the patients delivered at the health centers 60(52%), with very few home deliveries of less than 5% (4.4%), labor duration spent in most cases was within 24hrs 57(53.3%). The fetal outcome was not promising in about 96(80%), meaning they ended up losing their babies either immediately or few hours post-delivery, and the average weight of the fetus born ranged between 3.6-4.5 kilogram in most of the women who sustained fistula 59(55%). **See table 2 below**

**Table 2:** Maternal and fetal characteristics of women with genitourinary repaired at Bugando Medical Centre.

| **Maternal/Fetal characteristics** | **frequency** | **Percentage** |
|---|---|---|
| **Maternal characteristics** |  |  |
| **Related causal** |  |  |
| Normal vaginal delivery | **32** | **26.7** |
| Caesarian section | **73** | **60.8** |
| C-Hysterectomy | **15** | **12.5** |
| **Place of delivery** |  |  |
| Home | **5** | **4.4** |
| Dispensary | **14** | **12.2** |
| Health Centre | **60** | **52.2** |
| Hospital | **36** | **31.0** |
| Before arrival | **0** | **0.0** |
| **Labor duration** |  |  |
| 12-24 | **57** | **53.3** |
| 24-48 | **30** | **28.0** |
| >48 | **20** | **18.7** |
|  | **Fetal characteristics** |  |
| **Fetal status** |  |  |
| Alive | **24** | **20.0** |
| Dead | **96** | **80.0** |
| **Fetal weight** |  |  |
| 2.5-3.5 | **30** | **28.0** |
| 3.6-4.5 | **59** | **55.0** |
| >4.5 | **18** | **16.8** |

### Fistula characteristics of women with genitourinary fistula repaired at Bugando Medical Centre

The majority of the women started to experience incontinence within the first 7 days post an obstetric event 106(88%), with a few of them who had a previous repair attempt 15(12.5%). The general health status of the women which was calculated as body mass index ranged between (18.5-24.9) (77%) to most of the women. The commonest site of the fistula was found to be juxta cervical fistula 50(41.7%), with fistula size ranging between 1.5-3.0 being the most frequent size documented 65(61%). Urethral length to the majority of women ranged between 2.5-3.5 cm (57%), with the most graded degree of fibrosis being grade II according to Goh’s classification being 79(66%). Patients with a single fistula hole were documented to be 98(82%), with few numbers of circumferential fistula of about 10(8.3%), and 19(15.8%) were reported to have ureteric fistulas following obstetric events

**Table 3:** Fistula characteristics of women with genitourinary fistula repaired at Bugando Medical Centre.

| **Fistula characteristics** | **frequency** | **Percentage** |
|---|---|---|
| **Fistula onset** |  |  |
| **1-7** | **106** | **88.0** |
| **8-14** | **8** | **7.0** |
| **>14** | **6** | **5.0** |
| **Fistula duration** |  |  |
| **1-3** | **66** | **55.0** |
| **4-6** | **25** | **20.8** |
| **>6** | **29** | **24.2** |
| **Site** |  |  |
| **Juxta cervical** | **50** | **42.0** |
| **Mid vaginal** | **6** | **5.0** |
| **Juxta urethra** | **16** | **13.0** |
| **Vault** | **11** | **9.0** |
| **VCVF** | **8** | **7.0** |
| **Others** | **29** | **24.0** |
| **Urethral length** |  |  |
| **>3.5** | **40** | **33.0** |
| **2.5-3.5** | **68** | **57.0** |
| **1.5-2.5** | **9** | **8.0** |
| **<1.5** | **3** | **3.0** |
| **Degree of scaring** |  |  |
| **I** | **36** | **30.0** |
| **II** | **79** | **65.8** |
| **III** | **5** | **4.2** |
| **Circumferential fistula** |  |  |
| **YES** | **10** | **8.3** |
| **NO** | **110** | **91.7** |

### Treatment outcome of women with genitourinary fistula repaired at BMC

Majority of the fistula repair in this study were done by surgeons with basic level knowledge in fistula repair 78(65%), and the remaining repair were taken over by expert surgeons in fistula repair 42(35%). Successful fistula closure for both expert and those with basic level was 96(80%) with a post repair incontinence of 24(20%) among the 120 surgeries conducted in this study. **See graph 1 below**

**Graph 1:**
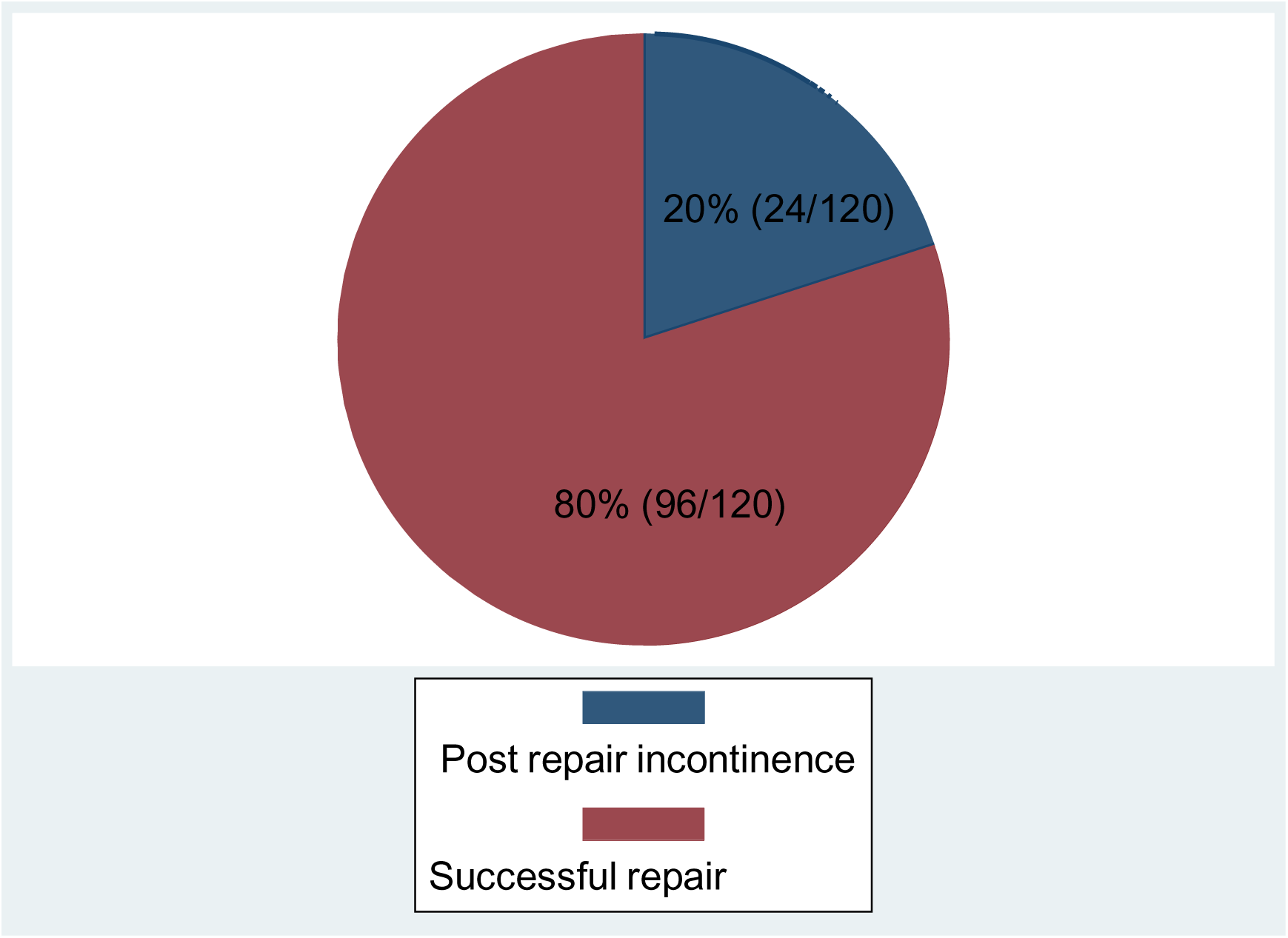
Treatment outcome of women with genitourinary fistula repaired at BMC.

### Factors associated with ongoing incontinence of women with genitourinary fistula repaired at Bugando Medical Centre

In this study both univariate analysis and multivariate logistic regression was used to find an association between fistula characteristics and the ongoing incontinence post fistulae repair, among the factors assessed only one showed increased risk and significant association to the ongoing incontinence post repair in univariate and multivariate logistic regression, that is fistula being circumferential 4.86[1.06-22.3] p-value 0.04. Other factors such as Body mass index <18.1, scarring grade III showed a protective effect as the Odds ratio was < 1. **See the table below for other factors.**

**Table 4:**
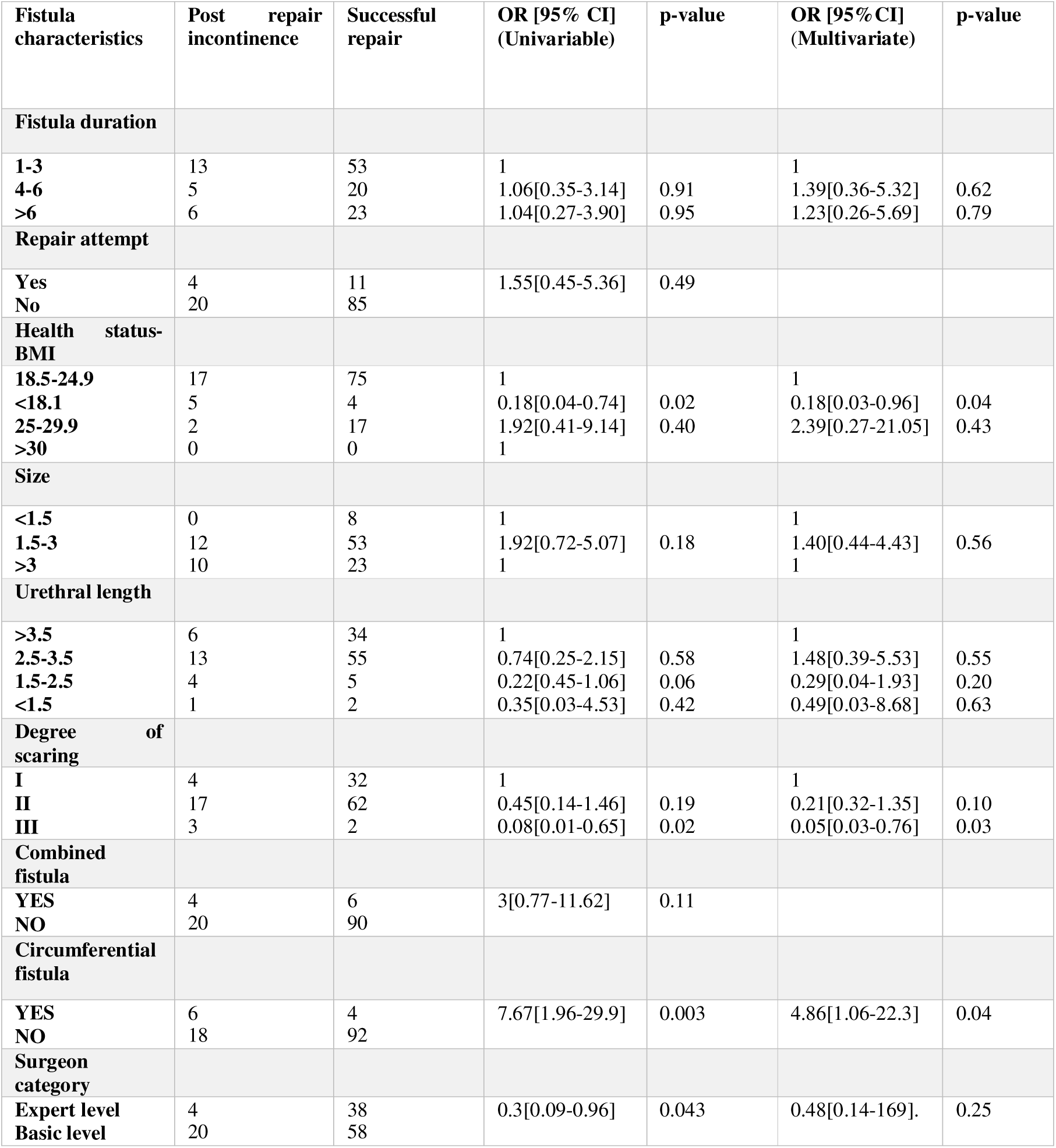
Factors associated with ongoing incontinence post fistula repair at BMC.

## DISCUSSIONS

Genitourinary fistula is still a topic of concern in the Low and middle-income countries especially the Sub-Saharan Africa and Asia, because both still have high incidence and are affected by similar factors such as cultural beliefs, poverty, pregnancy at a young age, early marriage, illiteracy, home deliveries, and shortage of skilled health providers to offer obstetric emergency services especially in rural areas(12). In this study majority of women were found to have maternal age between 15-30 years 60(50%) these findings can be explained by the fact that most of the women were from the rural areas around the lake zone area where cultural, beliefs and norms(48) allow early marriage in young women. these findings were found to be similar to the three studies conducted at BMC(12,16,17) due to geographical position and population studied similarities, the maternal age difference was observed in a study done in Pakistan-2004 by Cook et-al with the age range of (13–17)80%(14) due to geographical deference and study duration differences of about 18 years apart. The majority of women were found to reside in rural areas 103(86%) due to differences in quality of the health care system in terms of accessibility and self-awareness on obstetric emergencies as compared to urban residents, these findings have been found similar to the nearby country Ethiopia where 85% of women were from rural areas(13), this can be due to similarities of geographical position but also the quality of the health care system as both countries are in low and middle income level.

Illiteracy was not found to be a major factor as about 71(50.9%) among the cases had acquired formal education, this can be due to the government effort on free basic education for all in Tanzania(49), but also a change of trend of fistula occurrence from obstruction related to more of iatrogenic gives a chance to anybody to be affected by surgical complication despite of your education level(50), this was also found similar to a study in Tanzania by Mselle et al where by (61.6%) had formal education, these similarities can be explained by geographical position and population studied similarities(12).

### Fetal and maternal characteristics of women with genitourinary fistula repaired at BMC

The majority of the women in this study were found to have undergone caesarian section as a mode of delivery 73(60.8%), this is explained by the increased number of CEmONC sites in Tanzania as it has increased the accessibility of emergency operative delivery(34,51), these findings were found to be similar to 2 studies in Tanzania where by caesarian section as a mode of delivery was found to be around 59%(16,17) and 1 study from Kenya where by caesarian section was about 60%, the similarities are due to equality or resembness of the health care system in the aspect of increasing accessibility of emergency obstetric operative services(52).

Most of the women in this study delivered in health facilities (96%) with only 4% home deliveries, this markedly improvement is explained by the Tanzanian government and the Ministry of Health efforts in improvement of the health care system(34,51), especially in the accessibility of obstetric services in both rural and urban areas, this was similar to a recent study at BMC by Adam et-al which showed 94%(53) health facility deliveries, the slight deference has been observed from a nearby country in Kenya with only 73%(8) health facility deliveries which can be explained by the differences in the study population. Fetal status post-delivery among women with genitourinary fistula in this study was found to be not promising as more than 50% of the women had still birth 96(80%) this is medically explained as delay in intervention to women with signs of obstructed labor(54), this has been found similar to a study from Kenya where by 78.6%(8) lost their babies, and a systematic review from Nigeria, Ireland, and Niger which reports (85-100%)(15,55,56) losing their babies, the similarities are explained by the pathophysiology of obstructed labor with delayed interventions. The deference have been observed in two studies at the same center (BMC) by Adam et al and Gumodoka et-al 60%, 65%(16,53) because Adam et-al study enrolled women from 2 different centers from different regions with different levels of health care system that was CCBRT-Dare-salaam and BMC, and Gumodoka et-al enrolled all women with fistulas including those with a non-obstetric origin so population and sample size deference’s explained the difference observed.

### Factors associated with ongoing incontinence post fistula repair among women repaired at BMC

Several factors were studied that have been reported in other studies to be associated with unsuccessful fistula repair, and found some factors to have a significant association with the ongoing incontinence in univariate analysis and multivariate logistic regression. Surgeon level category has been observed not to show an association with the ongoing incontinence post repair despite a general success rate of 90% among the expert group as compared to 74% among the basic level group observed 0.48[0.14-1.69] with a p-value of 0.25, this is explained by the small sample size in this study. The observed findings were found to be similar in terms of differences in successful repair among the two groups to a study done in Nigeria where surgeons who were experts in fistula repair were found to have a success of 86% as compared to 64% from those with basic knowledge in fistula repair(47) though statistical significance was not observed in this study due to sample size differences.

A first fistula repair attempt was found to have an added advantage in successful fistula repair as it had 81% success as compared to those with previous repair 73%, the deference can be explained by the few cases of women with previous repair attempt **(15-cases)** as compared to those with first fistula attempt (**105-case),** these findings were found to be low as compared to 2 studies which reported a success of 93-95% for first-time repair attempt(46,57), the slightly deference is due to deference in study population studied, because in the two studies enrolled only women with obstetric fistula which are labor related as compared to iatrogenic and obstructed labor related in this study, however no significant association with the ongoing incontinence was observed in univariate analysis despite a suggestive risk from the Odds ratio 1.55[0.45-5.36] p value 0.49, this is due to small sample size in this study. Combined fistula showed a 3 fold risk but could not show any statistical significance to affect the outcome 3[0.77-1.62] with a p value 0 11, this is explained by the involvement of women with urinary fistula and fecal incontinence together as cases of combined fistula and not only those with RVF and VVF, since the effect of RVF/VVF is not similar to VVF/fecal incontinence hence it affected its association to post repair incontinence(31,58). The observed findings were similar to a study(31) in Kenya which come-up with a success of 67% among women with combined fistula, this can be explained by the similarities of the levels of the health care system in the aspect of health care providers ability and population studied as both studies were conducted in east Africa.

Labor duration in this study was not found to have a statistical significance to affect the post repair outcome 0.97[0.57-1.65] with a p-value of 0.91, this is explained by the recall bias observed among women who participated in this study which lead us to categorize labor duration by approximating hours to fit in either within 12hrs, 24-48, and >24hrs, this was similarly observed in a meta-analysis study(22) with 19 studies 15 from Sub-Saharan Africa and 4 from the middle east which reported more than 20-95% of women with fistula labored> than 24hrs as compared to 46% which was found in this study, but the recall bias was also reported to be a confounding factor. The urethral length was also assessed in this study but very few cases were found to have a urethral length less than 2.5cm(11-cases) that has been reported to affect the fistula outcome especially post repair stress incontinence, a 1.5 fold risk was observed in a category between 2.5-3.5 cm 1.48[0.39-5.53] with a p value of 0.55 but did not show any statistical significance, also that of 1.5 and between 1.5-2.5 cm observed to be protective which is contradicting with many studies, due to the observed few case with a short urethral length of less than 2.5 cm, all these results are contradicting to the expected pathological effect of a short urethral to affect the post repair incontinence(59) as it was also reported in the other studies that the urethral length less than 3cm is mostly likely associated with post repair stress incontinence(43). A systematic review study also reported an effect of urethral length to be much related to post repair stress incontinence(3), however this reported association was not found evident in this study as post repair stress incontinence was not assessed as one of the outcomes because it could have affected the outcome of surgeon level category because the fistula hole could close but patient end with stress incontinence which could be labelled as post repair ongoing incontinence.

The degree of scarring grade II and III were not found to be the risk of post repair incontinence, with grade III showing a protective effect 0.05[0.03-0.76] with a significant p-value of 0.03, these observed findings are contradicting to the pathological effect of a scared tissue to the healing process of a fistula repair(60), however these observed findings can be explained by the small number of cases in grade III category as compared to I and III. These findings were found different from a systematic review of a study done in 4 countries, Nigeria, Niger, Uganda, and Bangladesh which reported a 1.5 fold higher chance to cause un-successfully repair(19), the observed deference is explained by study design deference as the systematic review was a retrospective study which could have information bias due to data recording errors and the differences in sample size as it involved 4 countries with different health care systems and geographical location. Another study in Congo reported different findings on the degree of scarring as compared to this study, a success rate of only 32%(42) among fistulas with fibrosis as compared to those with no fibrosis, compared to 53% success rate observed in this study, this is explained by the difference in classification methods as Waddijk was used in Congo while Goh’s classification was used in this study, but also the difference in follow-up period as 3-month follow-up was used in Congo as compared to 2 weeks in this study, all these two factors can explain the differences observed.

Circumferential fistula showed statistical significance in both univariate analysis and multivariate logistic regression 7.67[1.96-29.9] with p-value 0.03 and 4.86[1.06-22.3] with a p-value of 0.04 and a 4.8 fold to affect the post repair incontinence, this significant association with the post repair ongoing incontinence can be explained by the reason that most circumferential were operated by surgeons with basic knowledge 6 out of 10, with the observed failure rate of 100%, with an observed general success rate of only 40% which was found to less as compared to a study from Congo which reported 72% success(41), and that of Uganda 58%(38), the observed deference are explained by selection bias of fistula cases as 60% of circumferential in this study were operated by a group of surgeons with a basic level knowledge in fistula repair while remembering circumferential fistulas are among the difficult fistula to repair. Fistula size between 1.5 -3cm was observed to be a risk by 1.4 fold to the post repair outcome but did not show any statistical significant 1.40[0.44-4.43] with a p-value of 0.56, despite the observed 100% success rate of fistula with < 1.5cm observed , few cases with fistula size <1.5 cm found in this study explain the observed findings, this is similarly to Magai et al (17) study at BMC due to similarities in population group studied, classification system as both used Judith Goh’s classification and geographical location. The documented success for >3cm fistula size in this study is 52% which is similar to a study in Uganda which reported a success rate of about 50%(38) this can be explained by less tissue to mobilize in large fistulas as compared to small size fistulas(38)(36) though it could not show any statistical significance to affect the post repair incontinence. Body mass index of <18.1 was observed to show a protective effect 0.18[0.03-0.96] with a p-value of 0.04, these findings were contradicting to the effect of less tissue to mobilize and general body immunity effect of low body mass index to the healing process and attaining the tension free repair(61) these is explained by the small number of women in this category with BMI less than 18.1. The BMI of 25-29.9 observed to be a risk to affect the outcome by 2.39-fold but was not found to be significant 2.39[0.27-21.65] with a p-value of 0.43. this is due to small number of women who had a body mass index less than 18.1and more than 24.9, however we couldn’t find studies that point out body mass index as an independent factor that is associated with post repair incontinence, most of the studies discuss body mass index as a risk of fistula occurrence rather than to affect the outcome(13,62,63)

Treatment outcome was also assessed in this study and found a general success of 80% which is still below the recommended success of 90% by FIGO which also allows an accepted failure rate of only 10%, these findings are explained by the fact that surgeries were performed by surgeons with different experience in fistula repair and the absence of a fistula protocol for patient selection based on complexity before planning repair as recommended by FIGO(19,20), as in this study each group of surgeons were in a position to choose any fistula case and operate without considering the complexity of the fistula characteristic, for example, all the circumferential fistula operated by a surgeon with basic level ended with a failure rate of 100% as compared to expert level 100% success rate.

### Study limitations

These study findings are from a single Centre and hence cannot represent the actual situation in other center’s that perform fistula surgeries and Tanzania in general.

Recall bias was observed in women especially on the variable of labor duration as some women could not tell the exact duration they stayed in labor.

### Strength of the study

Both post repair outcome and factors associated with post repair incontinence were all addressed as compared to previous studies which just addressed the outcome without focusing no individual factors that contribute to the effect.

This study gave chance to surgeons to evaluate themselves on the hard work they preform to help women with genitourinary fistula in terms of success and factors that affect their success.

### Conclusion

The general treatment outcome was observed to be an 80% success rate with an observed post repair incontinence of 20%. Complex fistulas such as circumferential have been observed to have a low success rate of only 40%, but also found to have an association with ongoing incontinence post repair.

### Recommendation

Expert knowledge should be impacted especially in complex fistula repair such as circumferential fistula and other complex fistula as they have been reported to have less success rate when operated by surgeons with basic knowledge in fistula repair.

## Data Availability

All data produced in the present study are available upon reasonable request to the authors

## Acknowledgements

The authors would like to acknowledge the technical support provided by the members of the Departments Obstetrics and Gynaecology at the Catholic University of Health and Allied Sciences and Bugando Medical Centre.

## Authors’ contributions

**FM, RK, EC**: conceived, designed, executed, Supervised, coordinated and **AK, EN** provided technical support to the study. **FM**: performed data analysis, and interpretation of data and prepared the first draft of the manuscript, which was critically reviewed by all authors. All authors have read and approved the final manuscript.

## Availability of data and materials

The dataset used and/or analysed during the current study are available from the corresponding author upon request.

## Ethical approval

This study was approved by Catholic University of Health and Allied Sciences and Bugando Medical Centre review board cleared the study (No.505/2021), and permission letter was sought hospital management.

